# BRACE: Biologically grounded Recommendation And Causal Estimation for personalised breast cancer chemotherapy

**DOI:** 10.64898/2026.12.22.26371229

**Authors:** Deanna Elizabeth Parkinson, Thuc Duy Le, Sindy Licette Pinero

## Abstract

Chemotherapy decisions in breast cancer are made for individual patients, yet most machine learning models in oncology predict outcomes only under the treatment a patient actually received. These models therefore cannot indicate whether the alternative treatment would have been better. In this study, we present BRACE, a decision support framework that estimates the individual effect of chemotherapy on survival and converts this estimate into a treatment recommendation. BRACE represents each patient by the PAM50 genes and ten routinely recorded clinical variables. It estimates treatment effects with CausalPFN, a pretrained causal foundation model that requires no task-specific training, and it abstains when a recommendation changes across refits. Because the evaluation cohorts are observational, we also introduce an evaluation protocol. It compares the doubly robust estimate of survival under each recommended policy with observed care and with two reference policies (chemotherapy for all and no chemotherapy for all), in patients for whom both treatments were realistic options. The protocol is repeated over seven training and test splits and verified on a semi-synthetic benchmark with known effects. In METABRIC, the BRACE policy performed as well as observed care and better than withholding chemotherapy from all patients in every split. Untreated patients whose care agreed with BRACE lived on average 17.9 months longer than those it would have treated. On the benchmark, CausalPFN correctly identified the direction of the treatment effect for 78% of patients and outperformed the causal survival forest in most settings. The protocol also shows that a trivial policy can match conventional alignment metrics, making it useful for any treatment recommender evaluated on observational data.

## 1. Introduction

Breast cancer is a heterogeneous disease in which patients with similar clinicopathological characteristics can experience markedly different results from the same treatment. It is the most commonly diagnosed cancer among women worldwide, with approximately 2.3 million new cases in 2022 (Bray et al., 2024). Tumors differ in their biology, disease progression, and response to treatment (Lüönd et al., 2021), and comprise several molecular subtypes, including Luminal A, Luminal B, HER2-enriched, and basal-like, each with distinct prognostic and therapeutic characteristics (Ferreira et al., 2025). In current practice, treatment decisions are guided by clinicopathological variables such as hormone receptor status, HER2 status, tumor grade, and molecular subtype (Waks & Winer, 2019). However, patients with similar clinical profiles may still respond differently to the same therapy. This limitation is particularly consequential for chemotherapy, where overtreatment exposes patients to unnecessary toxicity and undertreatment can reduce survival. A reliable tool for identifying which patients are likely to benefit from chemotherapy would therefore directly support clinical decision-making and reduce both overtreatment and undertreatment.

Treatment recommendations are fundamentally counterfactual problems that most predictive models do not address. Current machine learning approaches in breast cancer are typically framed as outcome prediction, estimating whether a patient will relapse, survive, or respond after receiving a particular treatment (Kourou et al., 2015; Li et al., 2020, 2021, 2025). Such models do not answer the question relevant to treatment selection: what the outcome would have been if the same patient had received a different treatment. The optimal treatment for an individual is the one expected to produce the greatest benefit for that patient, which may differ from the treatment with the best average outcome in the population. Answering this question requires a causal formulation that targets conditional average treatment effects rather than outcome associations alone (Angus & Chang, 2021).

Causal inference provides a framework for estimating how treatment effects vary across groups of patients with different characteristics (Angus & Chang, 2021). Causal trees partition covariate space into subgroups with differing estimated effects (Athey & Imbens, 2016), while causal survival forests accommodate right-censored outcomes. These estimators must be refitted for each new cohort, and high-dimensional transcriptomic inputs complicate estimation (Berisha et al., 2021).

Prior-data-fitted networks offer a different approach. They are pretrained on many simulated datasets and then make predictions for a new dataset by using its labeled examples as context (Müller et al., 2022; Hollmann et al., 2025). CausalPFN applies this approach to causal effect estimation (Balazadeh Meresht et al., 2025). Because it requires no task-specific training, a new cohort can be analyzed in a single step, which suits clinical settings where data accumulate continuously.

Two considerations guided the choice of input: the number of features and the way treatment was assigned. PAM50 provides an established gene list associated with intrinsic subtyping and prognosis (Parker et al., 2009), and because the panel is already measured in a commercial diagnostic assay, a model built on it has a practical route to clinical deployment. In observational cohorts, however, clinicians allocate chemotherapy based on factors such as age, nodal status, and grade, so an estimator that uses only gene expression cannot separate the treatment effect from the reasons it was given. BRACE therefore represents each patient by the PAM50 expression values together with the routinely recorded clinical variables that inform the chemotherapy decision.

We propose BRACE, a framework that pairs this representation with a causal effect estimator and converts the estimated effects into patient-level chemotherapy recommendations, abstaining where a recommendation is unstable. We develop and evaluate BRACE on METABRIC (Curtis et al., 2012), assess transfer to GSE20685 (Kao et al., 2011), and benchmark it against alternative estimators and 21 alternative biological inputs. Because the cohorts are observational, we evaluate recommendations mainly by the doubly robust value of the recommended policy, compared with observed care and with the two constant policies. We complement this with Kaplan–Meier estimates (Kaplan & Meier, 1958), log-rank tests and RMST contrasts (Uno et al., 2014, 2015) within each observed treatment arm, and we verify the estimator on a semi-synthetic survival benchmark with known effects.

The main contributions of this study are as follows:

1. We define a modular framework that combines a compact biological representation with clinical context, a treatment effect estimator that requires no retraining, and a recommendation rule that abstains when a recommendation is unstable across refits.
2. We introduce an evaluation protocol for treatment recommenders on observational cohorts. It combines overlap diagnostics after clinical adjustment, a doubly robust policy value compared with observed care and two reference policies, uncertainty from repeated splits, and a semi-synthetic benchmark with known effects. The protocol shows that a trivial policy can match the best input on conventional alignment metrics, whereas the policy value distinguishes between them.
3. We benchmark 22 biological inputs and two estimators. PAM50 with clinical variables is the only input whose policy value exceeds the no chemotherapy policy in every split while matching observed care, and CausalPFN has the lowest regret in 26 of 36 benchmark settings.

The remainder of this study is organized as follows. Section 2 reviews related work. Section 3 describes the cohorts, the BRACE framework and the evaluation protocol. Section 4 reports the results on METABRIC, across inputs and splits, and on the semi-synthetic benchmark. Section 5 discusses the findings and their limitations, and Section 6 concludes.

## 2. Related work

### 2.1. Prediction and treatment effect estimation in breast cancer

Machine learning in breast cancer has concentrated on outcome prediction: models that estimate relapse, survival or response to the treatment a patient actually received, from clinical, imaging or molecular data (Kourou et al., 2015; Li et al., 2020, 2021, 2025). Multigene prognostic signatures follow the same logic. PAM50 assigns intrinsic subtypes with distinct prognosis (Parker et al., 2009), and assays derived from Oncotype (Paik et al., 2004), MammaPrint (van ‘t Veer et al., 2002), EndoPredict (Filipits et al., 2011), Blueprint (Krijgsman et al., 2012) and the Breast Cancer Index (Zhang et al., 2013) stratify the risk of recurrence. A low risk score is often interpreted as a reason to withhold chemotherapy; however, prognosis and treatment benefit are different quantities, since a patient can have a poor prognosis and gain nothing from chemotherapy, or a good prognosis and still benefit from it. Treatment selection requires the difference between the outcomes a patient would have under each option, which is a causal rather than a predictive target (Angus & Chang, 2021).

### 2.2. Heterogeneous treatment effect estimators and foundation models

Methods for conditional average treatment effects estimate how the effect of an intervention varies with covariates. Causal trees partition the covariate space into subgroups with different estimated effects (Athey & Imbens, 2016), and causal survival forests extend honest forests to right-censored outcomes (Wager & Athey, 2018; Cui et al., 2023). These estimators are fitted anew for each cohort, and their accuracy deteriorates when the covariate space is large relative to the number of patients, which is the usual situation with transcriptomic inputs (Berisha et al., 2021). Prior data fitted networks follow a different approach: a transformer is pretrained once on a large library of simulated data-generating processes and then performs inference for a new dataset in a single forward pass, with the labeled data supplied as context (Müller et al., 2022; Hollmann et al., 2025). CausalPFN applies this idea to causal effect estimation by pretraining on processes that satisfy ignorability, so that the network outputs conditional effect estimates without task-specific gradient updates (Balazadeh Meresht et al., 2025). BRACE applies a causal foundation model of this kind to chemotherapy recommendation from gene expression and clinical data, and examines how to evaluate such a recommender.

### 2.3. Evaluating treatment recommenders on observational cohorts

Retrospective cohorts such as METABRIC (Curtis et al., 2012) and GSE20685 (Kao et al., 2011) record the treatment each patient received and the subsequent outcome, but never the outcome under the alternative treatment. A common evaluation compares survival between patients whose recorded treatment agreed with a recommendation and patients whose treatment did not, with Kaplan–Meier curves (Kaplan & Meier, 1958), log-rank tests and restricted mean survival time contrasts (Uno et al., 2014, 2015). As shown in Section 4.4, a policy that recommends the majority treatment to every patient can win this comparison, because agreement then coincides with the group with the better prognosis. This study uses off-policy evaluation. The value of a policy is the mean outcome the cohort would have if every patient were treated as the policy recommends. It is estimated with inverse probability weighting and with doubly robust estimators, which combine a propensity model with an outcome model and remain consistent if either model is correct (Robins et al., 1994; Dudík et al., 2011). We apply these estimators to restricted survival after adjusting for the clinical variables that determine treatment, and compare every recommender with observed care and with the two constant policies on the population where both treatments were realistically available.

## 3. Methods

### 3.1. Overview of BRACE

BRACE integrates retrospective cohorts, a biological representation with clinical context, an effect estimator, and a binary recommendation rule with abstention (Figure 1). Positive estimated effects map to chemotherapy and non-positive effects to no chemotherapy. A recommendation is reported as confident when its sign is the same in all refits on training subsamples; otherwise, the patient is flagged for abstention. Recommendations are evaluated by the restricted survival value of the resulting policy, compared with observed care and two reference policies. They are also evaluated by survival contrasts within each observed treatment arm, over repeated splits, across cohorts, and on a semi-synthetic benchmark with known effects.

**Figure 1:**
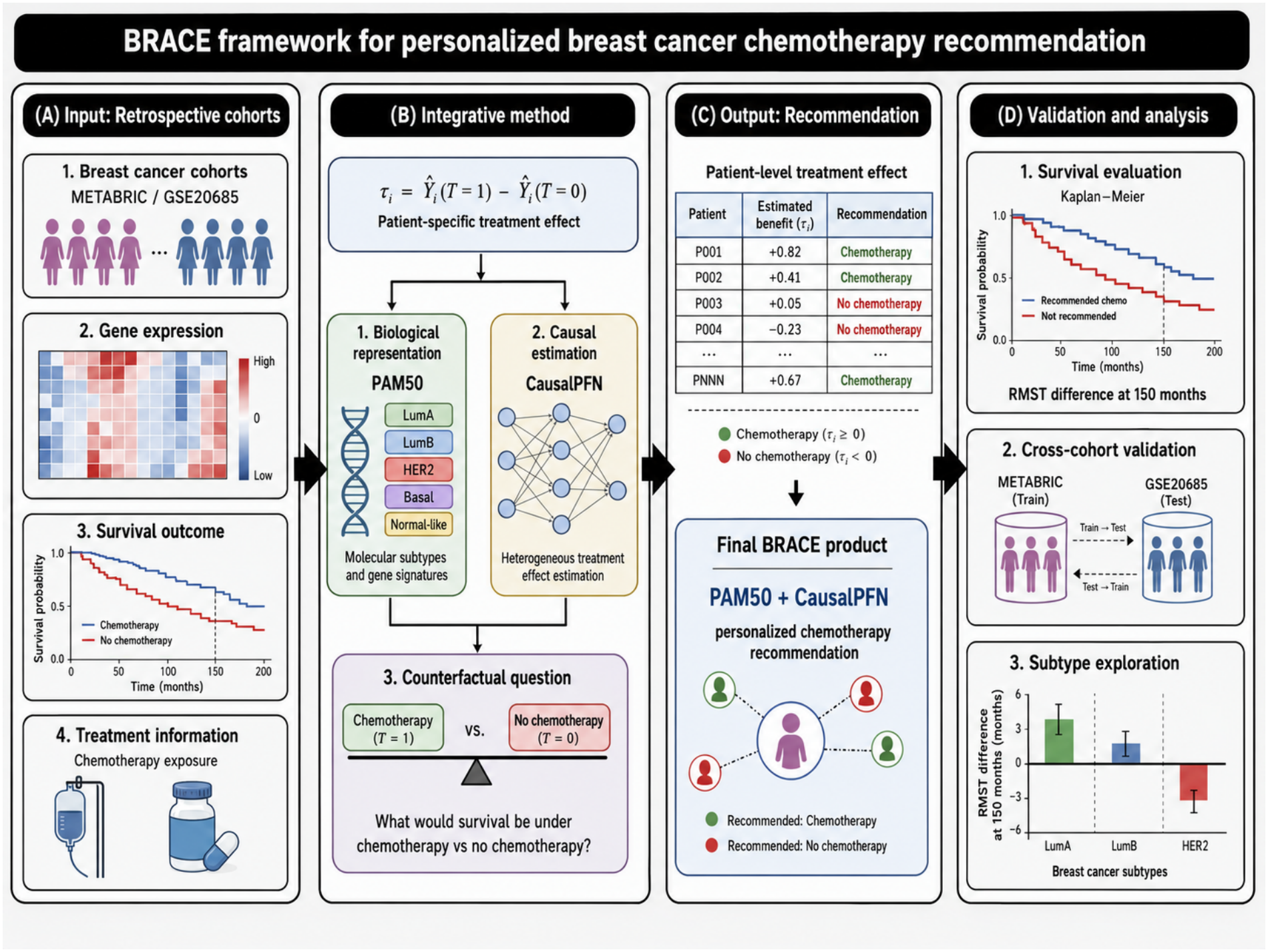
The BRACE workflow. The framework combines PAM50 expression and routinely recorded clinical variables with CausalPFN, a causal foundation model for estimating heterogeneous treatment effects, and converts the estimated effects into recommendations with an abstention option. Benchmark experiments against alternative estimators and 21 alternative inputs, and a semi-synthetic benchmark with known effects, justify the choice of input and estimator.

### 3.2. Problem formulation

We adopt the potential outcomes framework (Rubin, 1974; Angus & Chang, 2021), in which each patient has a potential survival time under chemotherapy and under no chemotherapy, but only one of them is observed. For patient *i*, we denote by *U*_*i*_ the observed follow up time (survival or censoring, whichever occurs first) and by *δ*_*i*_ the event indicator. The target of interest is the conditional average treatment effect (CATE) on restricted survival, *τ*_*h*_(*x*), defined as the expected difference in survival time up to a horizon *h* between chemotherapy and no chemotherapy for patients with covariates *X* = *x*. Its identification from observational data relies on consistency, conditional exchangeability given *X*, and overlap (0 *<* Pr(*T* = 1 | *X* = *x*) *<* 1), together with standard assumptions for censoring. In BRACE, the conditioning set *X* includes PAM50 expression values and the clinical variables that inform chemotherapy assignment, so the estimator can access the variables driving treatment; a gene-only variant is evaluated for comparison.

### 3.3. Datasets

Two retrospective breast cancer cohorts were used. METABRIC (Curtis et al., 2012) served as the primary development and evaluation cohort, and GSE20685 (Kao et al., 2011) was used for external cross-cohort evaluation. We included patients with available survival time, event status, chemotherapy status, and gene expression data; we applied no additional clinical inclusion or exclusion criteria beyond data completeness. The METABRIC cohort was accessed through cBioPortal (Cerami et al., 2012; Gao et al., 2013), and GSE20685 through the `GEOquery` package in R (Davis & Meltzer, 2007). After harmonization, the two datasets shared 17,941 unique genes.

### 3.4. Preprocessing

We encoded chemotherapy as the intervention of interest, with *T* = 1 indicating receipt of chemotherapy and *T* = 0 indicating no chemotherapy. We retained overall survival time in months and converted survival status into a binary event indicator. Categorical clinical variables were encoded according to standard rules: variables with 2 unique values were encoded as binary, and those with more than 2 categories were one-hot encoded. The primary BRACE representation *X* consists of the expression values of the 50 PAM50 genes and ten clinical variables recorded at diagnosis: age, number of positive lymph nodes, Nottingham Prognostic Index, oestrogen receptor status by immunohistochemistry, menopausal state, histological grade, tumour size, tumour stage, HER2 status and progesterone receptor status. We took grade, size, stage, HER2, and PR from the cBioPortal clinical sample file and joined them on patient identifier. We replaced missing clinical values with the training-partition median and added a missingness indicator for each affected variable, yielding 65 features; expression values had no missing entries. Gene-only variants use the 50 PAM50 genes alone, and clinical-only variants use the 15 clinical columns. Subtype analyses use the subtype labels supplied with each cohort.

This binary encoding records whether a patient received chemotherapy but not the regimen, dose, number of cycles, or whether it was administered before or after surgery. Chemotherapy benefit depends on these factors, so the treatment variable should reflect chemotherapy receipt rather than a specific protocol.

For retrospective evaluation, RMST was calculated over a 150-month horizon, which covers the period in which a chemotherapy decision is most consequential and limits reliance on the sparsely observed tail of follow-up. We use the same horizon for the policy value.

CausalPFN models a scalar outcome, so the outcome supplied to it was the observed follow-up time truncated at 360 months, min(*U*_*i*_, 360); censoring is then accounted for at the evaluation stage through Kaplan–Meier estimation, inverse probability of censoring weights and RMST comparisons. Two censoring aware alternatives were run as sensitivity analyses: an inverse probability of censoring weighted (IPCW) pseudo outcome at 150 months (Robins & Finkelstein, 2000), with censoring weights estimated by Kaplan–Meier in each treatment arm of the training partition, and jackknife pseudo observations of the RMST at 150 months (Andersen et al., 2004). The causal survival forest benchmark uses the event indicator directly during fitting.

### 3.5. Treatment effect estimation

For each query patient, CausalPFN uses the labelled training context to estimate the conditional treatment effect 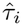, that is, the difference between the estimated outcomes under chemotherapy and under no chemotherapy (Balazadeh Meresht et al., 2025).

CausalPFN produces these estimates through in-context learning. A single transformer was pretrained once on a large library of simulated datasets that satisfy ignorability (Balazadeh Meresht et al., 2025). Given an observed cohort (covariates, treatment and outcome) and a query patient, it returns the estimated effect 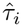 in one forward pass, without further training. A new cohort can therefore be analysed without retraining the model.

CausalPFN was run in Python 3.12 with the `causalpfn` package (version 0.1.4) and its released checkpoint `causalpfn_v0.pt`, using the `CATEEstimator` class with default hyperparameters and a fixed random seed (123). Missing clinical covariates were handled by median imputation with indicators as described above; the checkpoint hash and the exact environment are released with the code. Full settings for CausalPFN and for the benchmark models are reported in Supplementary Table S1.

For within-cohort experiments, models were fit on the training partition, and treatment effects were estimated only for patients in the held-out testing partition. Outcomes from the testing partition were not supplied to the estimator during prediction. Cross-cohort experiments were similarly trained on one cohort and evaluated on the other without incorporating outcomes from the evaluation cohort during estimation, to exclude test outcomes from inference.

The estimated effects were assigned to binary recommendations using a threshold of zero,

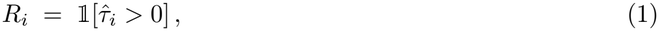

so that a patient was recommended chemotherapy when 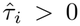 and no chemotherapy when 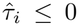. To express recommendation uncertainty, the estimator was refitted on seven random 80% subsamples of the training partition, one per seed listed in Supplementary Table S2, with the test set fixed. A recommendation is confident when all seven refits agree on the sign of 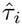; otherwise BRACE abstains. Results are reported for all patients and for the confident subset. The recommendation procedure is summarized in Algorithm 1.

#### Algorithm 1

BRACE recommendation and survival-based evaluation

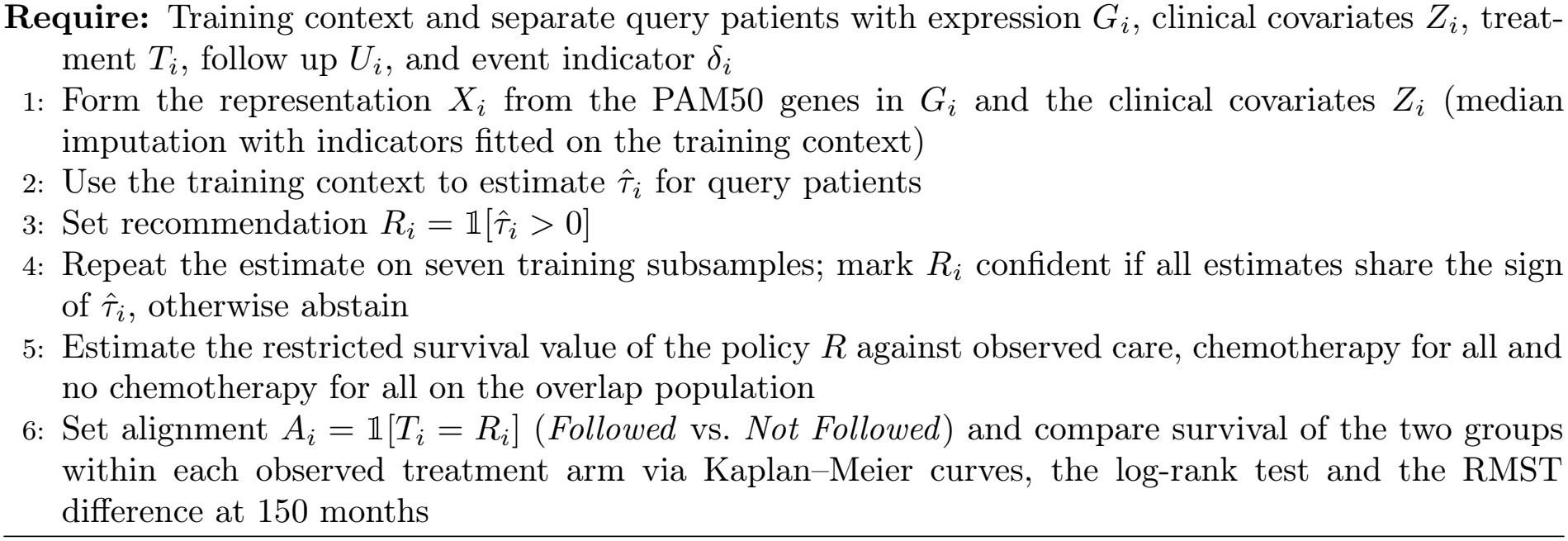

### 3.6. Evaluation

Recommendations were retrospectively evaluated by comparing patients whose observed treatment matched the model recommendation with those whose observed treatment did not. Each patient was assigned an alignment label

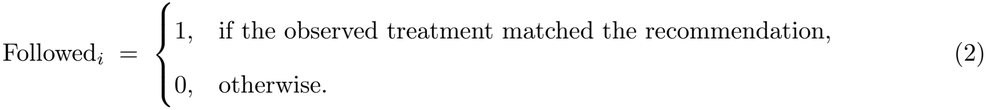

Kaplan–Meier curves, log-rank tests and the RMST difference at 150 months (Followed minus Not Followed) describe survival alignment within each observed treatment arm and pooled over the test set. These contrasts are descriptive. Because treatment was not randomized, they mix the recommendation’s value with each group’s prognosis and the reasons for treatment. In addition, a policy that recommends the majority treatment to everyone agrees with most observed decisions by construction. We therefore report them together with the composition of the aligned groups (Section 4.3) and use the policy value of the next subsection as the primary quantitative criterion. All analyses were repeated over seven random training and test splits (seeds 123, 26, 314, 11, 24, 150 and 111); results are reported for the primary split (seed 123) with the mean and range across the seven splits. Log-rank and RMST comparisons are reported without correction for multiple testing.

### 3.7. Policy value and overlap diagnostics

To estimate the value of the recommendation policy itself, rather than the survival of aligned patients, we used the restricted survival value of a policy, defined as the mean restricted survival time at *h* = 150 months if every patient were treated as the policy recommends. We compared the BRACE policy with observed care and with the two constant policies (chemotherapy for all, no chemotherapy for all). Policy values were estimated with the inverse probability weighted (IPW) and doubly robust (DR) estimators (Robins et al., 1994; Dudík et al., 2011), adapted to right censoring with inverse probability of censoring weights. The propensity model was an *ℓ*_2_ penalized logistic regression on the clinical variables and the PAM50 representation, with propensities clipped to [0.02, 0.98], and the outcome models were ridge regressions fitted by treatment arm on the training partition. Policy values were estimated on the overlap population (0.1 *≤ e*(*x*) *≤* 0.9), where *e*(*x*) is the estimated propensity of chemotherapy, with percentile bootstrap confidence intervals from 500 resamples. Overlap diagnostics, the full model specifications and the sensitivity analyses are described in the Supplementary Material.

Every policy is compared with three reference policies on the same population: observed care, chemotherapy for all and no chemotherapy for all. These references allow us to distinguish a recommender that learns from the data from one that simply reproduces the majority treatment. The same estimator was applied to each of the 22 inputs in each of the seven splits, and inputs are ranked by the mean difference between the value of their policy and the value of observed care.

### 3.8. Benchmark experiments

Additional experiments justify the choices that define BRACE. First, a semi-synthetic benchmark with known effects tests whether the estimator recovers who benefits. We kept the real covariates of the METABRIC split (65 features; 1,386 training and 594 test patients) and simulated treatment and survival. The propensity was *e*(*x*) = expit(*a*_0_ +*z*), where *z* is a standardized linear score of age, NPI, ER status and the expression of ERBB2 and FOXA1, with *a*_0_ set to give treated shares of 50%, 20% and 10%. Survival times followed a Weibull accelerated failure time model in which chemotherapy shifts log survival time by an amount depending on ESR1, MKI67 and age, so that 44% of test patients truly benefit. Censoring was uniform at 0%, 20%, 40%, or 60%, and we added 0, 50, or 200 noise features. We replicated each of the 36 settings ten times. CausalPFN, with the primary outcome and with the IPCW outcome, and the causal survival forest (Cui et al., 2023) (grf, horizon 150 months) were compared on the precision in estimating heterogeneous effects (PEHE) of *τ*_150_(*x*), the share of patients whose estimated effect has the correct sign, and the regret, defined as the true value of the optimal policy minus the true value of the recommended policy in months of RMST at 150. Second, on METABRIC, we compared CausalPFN against a random baseline, a causal tree (Athey & Imbens, 2016) and the causal survival forest. Third, we replaced the representation with 21 alternative biological inputs: correlation based gene rankings (Guyon & Elisseeff, 2003), fourteen curated research gene sets (including gene subsets derived from Oncotype (Paik et al., 2004), MammaPrint (van ‘t Veer et al., 2002), EndoPredict (Filipits et al., 2011), Blueprint (Krijgsman et al., 2012) and Breast Cancer Index (Zhang et al., 2013) signatures) and gene sets obtained from control theory (Vinayagam et al., 2016); descriptions and sources are in Supplementary Table S6. Fourth, we evaluated transfer across cohorts by training in METABRIC and testing in GSE20685, and vice versa. Implementation details for all benchmark methods are in Supplementary Table S1.

### 3.9. Implementation and compute

The environment (causalpfn 0.1.4, torch 2.14.1, R 4.5.3, grf 2.6.1), the checkpoint hash and every run script are released with the code. All experiments used the zero recommendation threshold in Equation (1); a sensitivity analysis applying thresholds of *−*20, *−*10, 0 and 10 to the test scores is reported in Supplementary Table S7.

## 4. Results

### 4.1. Cohort characteristics

The METABRIC cohort contained 1,980 patients, of whom 412 received chemotherapy and 1,568 did not. In baseline comparisons, chemotherapy patients had lower observed survival than untreated patients; therefore, any evaluation based on recommendations must be interpreted in light of this observational imbalance. The GSE20685 cohort included 327 patients: 268 received chemotherapy and 59 did not, which is the opposite imbalance to METABRIC. This contrast makes GSE20685 a useful test of recommendation stability under cohort shift. In the primary split (seed 123), the METABRIC training context contained 1,386 patients and the test set 594 (136 treated, 458 untreated).

### 4.2. Treatment overlap in METABRIC

Table 1 summarizes treatment overlap in the test set. On gene expression alone, the two arms share substantial support (30% of patients outside the 0.05 to 0.95 propensity range), but once the clinical determinants of chemotherapy are included, assignment becomes close to deterministic: 58% of patients fall outside that range, and the effective sample size of the 136 treated patients falls to 5.5. These results indicate that METABRIC allocated chemotherapy largely according to clinical rules, with two consequences for the analysis. A gene-only model cannot access the variables that determined treatment, and any comparison between patients who did and did not receive chemotherapy must be restricted to the population in which both options were realistically available, namely 173 of the 594 test patients with an estimated propensity between 0.1 and 0.9. All policy values reported below refer to this overlap population.

**Table 1:** Treatment overlap in the METABRIC test set (*n* = 594) under different adjustment sets. Chemotherapy propensity is fitted on the training partition. ESS is the effective sample size of the inverse probability weights; percentiles are the 5th, 50th and 95th of the estimated propensity.

|  | **Clinical** | **PAM50** | **Clin. + PAM50** | **+ co-treat.** |
|---|---|---|---|---|
| Outside 0.05–0.95 | 51% | 30% | 58% | 61% |
| ESS, treated (*n* = 136) | 2.5 | 48.7 | 5.5 | 5.9 |
| ESS, untreated (*n* = 458) | 33.2 | 383.7 | 6.1 | 15.6 |
| Propensity, treated | 0.07/0.69/0.98 | 0.05/0.41/0.81 | 0.06/0.68/0.99 | 0.05/0.73/0.99 |
| Propensity, untreated | 0.00/0.03/0.44 | 0.02/0.07/0.58 | 0.00/0.02/0.45 | 0.00/0.02/0.42 |

### 4.3. Policy value of BRACE on METABRIC

With PAM50 expression and clinical variables as input, BRACE recommended chemotherapy for 105 of 594 test patients and no chemotherapy for 489 (Table 2). It agreed with recorded treatment for 445 patients (74.9%) and would change treatment for 149: 59 untreated patients recommended chemotherapy (mean age 71.3 years; 45 of 56 ER positive; 30 of 55 node positive) and 90 treated patients recommended no chemotherapy (mean age 47.5 years; 32 of 89 ER positive; 66 of 82 node positive). The two groups differ in age, receptor status and nodal involvement, as would be expected when a recommender departs from a clinical rule in both directions.

**Table 2:** Cross-tabulation of observed chemotherapy and BRACE recommendation (PAM50 with clinical variables) in the primary METABRIC test set (*n* = 594). Diagonal cells form the Followed group; off-diagonal cells form the Not Followed group.

|  | **Rec. no chemo** | **Rec. chemo** | **Total** |
|---|---|---|---|
| Observed chemotherapy | 90 | 46 | 136 |
| Observed no chemotherapy | 399 | 59 | 458 |
| Total | 489 | 105 | 594 |

Table 3 reports the restricted survival value of each policy on the overlap population. The doubly robust value was 112.1 months under BRACE, 112.5 under observed care, 112.6 under chemotherapy for all and 106.3 under no chemotherapy for all. BRACE therefore matched the decisions that clinicians actually made (difference *−*0.4 months, 95% CI *−*18.6 to 14.6) and improved on withholding chemotherapy from everyone by 5.8 months (95% CI *−*12.0 to 17.9). The result was consistent across the seven splits: the policy value of BRACE exceeded that of the no chemotherapy policy in every split, by 8.3 months on average (range 4.0 to 15.1), and its difference from observed care averaged 2.8 months (range *−*3.4 to 12.5), the highest of all inputs (Table 5).

**Table 3:** Estimated restricted survival value (RMST at 150 months) of each treatment policy on the overlap population of the METABRIC test set, with clinical and PAM50 adjustment, for all patients and for the subset with a confident recommendation. IPW: Hajek inverse probability weighted estimator with censoring weights; DR: doubly robust estimator (Dudík et al., 2011). Bootstrap 95% CIs (500 resamples) are given for the DR contrasts of BRACE against observed care and against no chemotherapy for all.

| **Population** | **Policy** | **IPW** | **DR** | **ESS** | **vs observed** | **vs no chemo** |
|---|---|---|---|---|---|---|
| All, *n* = 173 | BRACE | 112.4 | 112.1 | 47 | −0.4 (−18.6, 14.6) | 5.8 (−12.0, 17.9) |
|  | Observed care | 112.5 | 112.5 | 123 |  |  |
|  | Chemo for all | 110.0 | 112.6 | 40 |  |  |
|  | No chemo for all | 106.1 | 106.3 | 47 |  |  |
| Confident, *n* = 104 | BRACE | 114.5 | 115.6 | 31 | −0.2 (−20.5, 15.3) | 7.2 (−1.5, 14.6) |
|  | Observed care | 115.7 | 115.7 | 78 |  |  |
|  | Chemo for all | 111.9 | 118.9 | 27 |  |  |
|  | No chemo for all | 106.1 | 108.4 | 27 |  |  |

The survival contrasts within the observed treatment arms are consistent with this result (Table 4; Figure 2). Among the 458 untreated patients, those whose care agreed with BRACE had an RMST 17.9 months longer than the 59 patients BRACE would have treated (95% CI 4.6 to 31.1; *p* = 0.008); across the seven splits this difference averaged 32.5 months (range 17.9 to 40.1) and was the most consistent of any input. Among the 136 treated patients, the difference was *−*12.3 months (95% CI *−*31.9 to 7.2; *p* = 0.22), compatible with both benefit and harm. The pooled difference was 13.6 months (95% CI 4.1 to 23.0; *p* = 0.005).

**Figure 2:**
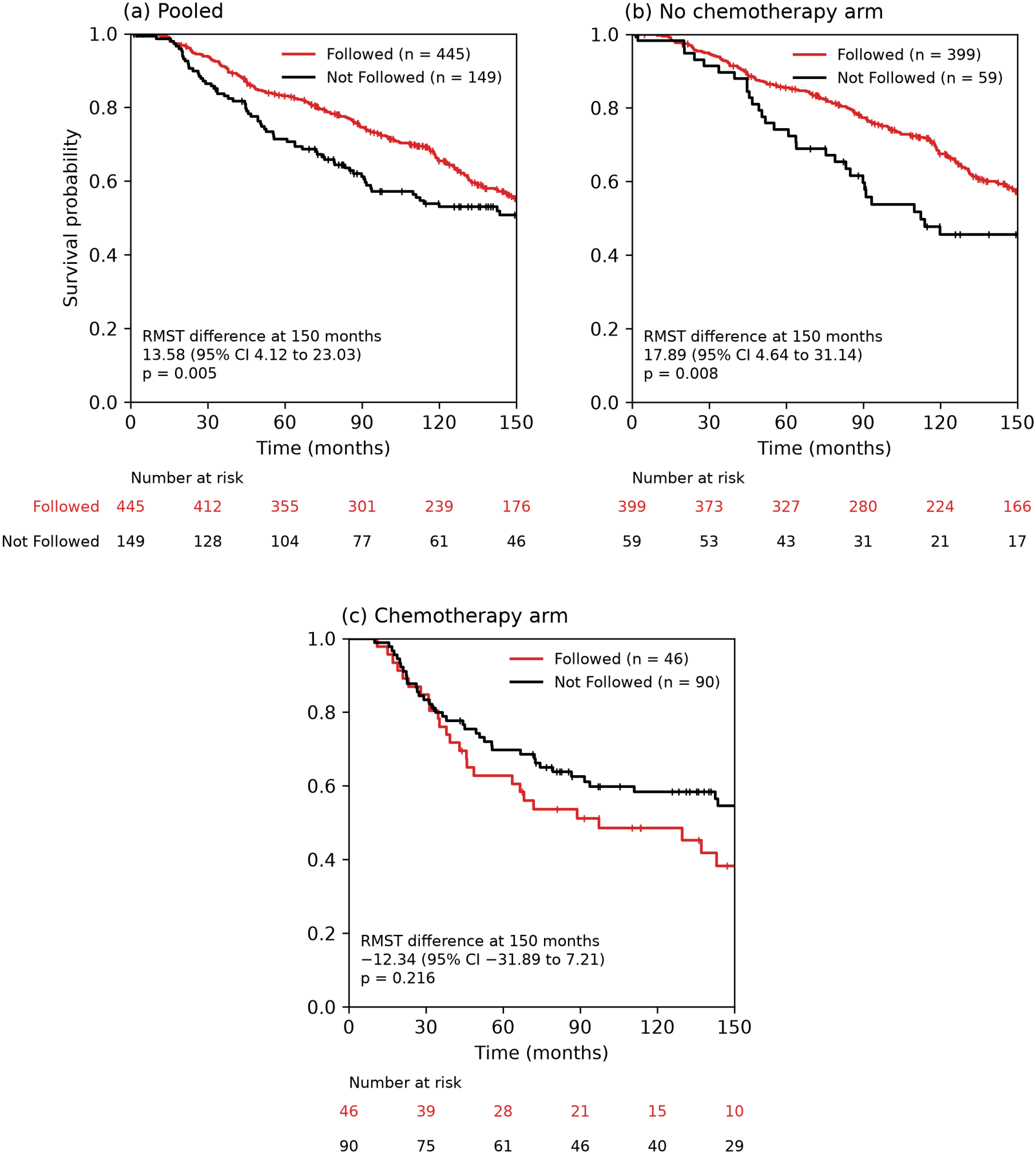
Kaplan–Meier curves at the 150-month horizon in the primary METABRIC test set (*n* = 594) with the PAM50 plus clinical representation: (a) all patients, (b) the no-chemotherapy arm, (c) the chemotherapy arm. Red denotes patients whose recorded treatment agreed with the BRACE recommendation (Followed) and black those whose treatment did not (Not Followed). The RMST difference (Followed minus Not Followed) and its 95% CI are shown in each panel.

**Table 4:** Survival alignment in the primary METABRIC test set with the PAM50 plus clinical representation. Within each observed treatment arm and pooled, the RMST difference (Followed minus Not Followed) is reported at the 150-month horizon with a 95% confidence interval, computed with the survRM2 estimator of Uno et al.; *p* is the corresponding RMST difference test.

| **Observed arm** | *n* | **Followed** | **Not Followed** | **RMST diff. (95% CI)** | *p* |
|---|---|---|---|---|---|
| No chemotherapy | 458 | 399 | 59 | 17.89 (4.64, 31.14) | 0.008 |
| Chemotherapy | 136 | 46 | 90 | −12.34 (−31.89, 7.21) | 0.22 |
| Pooled | 594 | 445 | 149 | 13.58 (4.12, 23.03) | 0.005 |

**Table 5:** Policy value of 22 biological inputs and three reference policies across seven METABRIC training and test splits. Values are the mean and (range) over splits of the doubly robust restricted survival value (months of RMST at 150) of the recommended policy minus that of observed care and minus that of no chemotherapy for all, on each split’s overlap population; the no chemotherapy arm column is the Followed minus Not Followed RMST difference among untreated patients, with the number of splits in which it is defined. The last column counts splits in which the policy recommended chemotherapy to no patient. Names of commercial panels denote the published gene lists supplied to the same estimator, not the assays.

| **Input** | **Feat.** | **vs observed care** | **vs no chemo for all** | **Untreated arm** | **Zero chemo** |
|---|---|---|---|---|---|
| PAM50 + clinical (BRACE) | 65 | 2.8 (−3.4, 12.5) | 8.3 (4.0, 15.1) | 32.5 (7) | 0 |
| Driver Foundation | 38 | 0.3 (−6.7, 8.9) | 5.8 (1.1, 11.6) | 5.3 (7) | 0 |
| *Ref.: observed care* |  | 0.0 | 5.5 (2.5, 11.1) |  |  |
| *Ref.: chemo for all* |  | −1.8 (−9.7, 8.2) | 3.7 (−6.4, 10.7) |  |  |
| Driver Extended WGS | 92 | −2.2 (−8.4, 11.7) | 3.3 (−2.7, 14.2) | 24.9 (7) | 0 |
| Pearson correlation | 100 | −2.6 (−9.3, 8.2) | 2.9 (−6.0, 10.8) | 8.6 (7) | 0 |
| PAM50 alone | 50 | −3.3 (−9.1, 0.9) | 2.2 (−1.2, 7.1) | 9.7 (7) | 0 |
| Driver Core | 40 | −3.5 (−12.9, 7.2) | 2.0 (−4.3, 9.7) | 8.0 (7) | 0 |
| Prolif Core CC | 42 | −4.2 (−7.4, −1.1) | 1.3 (−1.2, 5.0) | 14.5 (5) | 0 |
| CT Type I, *K<sub>out</sub>* | 100 | −4.8 (−9.8, −2.2) | 0.7 (−1.0, 4.0) | 13.7 (6) | 0 |
| TCGA BRCA Cohorts | 32 | −4.9 (−10.7, −1.7) | 0.6 (−3.2, 3.7) | 6.9 (7) | 0 |
| Blueprint-derived | 74 | −5.0 (−11.0, −2.5) | 0.5 (−0.8, 3.7) | 0.1 (3) | 2 |
| Interval Screen | 45 | −5.1 (−9.5, −0.3) | 0.4 (−5.6, 4.4) | 11.0 (7) | 0 |
| TCGA BRCA All | 49 | −5.2 (−11.8, −1.7) | 0.2 (−2.1, 2.9) | 18.1 (7) | 0 |
| TCGA BRCA Subgroups | 17 | −5.5 (−11.1, −2.3) | 0.0 (0.0, 0.2) | — | 6 |
| *Ref.: no chemo for all* |  | −5.5 (−11.1, −2.5) | 0.0 |  |  |
| EndoPredict-derived | 8 | −5.5 (−11.1, −2.5) | 0.0 | — | 7 |
| CT Type II, *K<sub>in</sub>* | 100 | −5.5 (−11.7, 1.4) | 0.0 (−2.8, 4.0) | 10.8 (6) | 0 |
| CT Type II, *K<sub>out</sub>* | 100 | −5.6 (−10.7, −2.1) | −0.1 (−1.5, 1.1) | 17.1 (7) | 0 |
| CT Type I, *K<sub>in</sub>* | 100 | −5.7 (−11.5, −3.0) | −0.2 (−0.9, 0.7) | 19.7 (5) | 0 |
| CT Type II, *K* | 100 | −5.7 (−11.4, −2.4) | −0.2 (−0.9, 0.9) | 8.2 (3) | 0 |
| BCI-derived | 10 | −6.0 (−11.1, −3.0) | −0.5 (−2.6, 0.3) | 17.2 (4) | 1 |
| Oncotype-derived | 11 | −6.3 (−10.5, −1.8) | −0.8 (−7.2, 4.8) | 2.5 (5) | 1 |
| CT Type I, *K* | 100 | −6.3 (−11.3, −2.5) | −0.8 (−4.1, 0.2) | 6.2 (4) | 1 |
| MammaPrint-derived | 23 | −6.5 (−10.9, −3.0) | −1.0 (−4.7, 1.5) | 5.2 (6) | 0 |

### 4.4. Comparison of 22 biological inputs over seven splits

To determine whether this result depends on the PAM50 panel itself or on the clinical context supplied with it, we compared 22 biological inputs. Table 5 ranks the 22 inputs by the mean difference between their policy value and the observed-care value across the seven splits, with the three reference policies on the same footing. PAM50 with clinical variables ranks first and is the only input whose policy value exceeds the no chemotherapy policy in all seven splits. Every gene-only input, including PAM50 alone (mean *−*3.3 months against observed care), falls below observed care. Most commercial and network-derived gene sets perform at or below the no-chemotherapy policy level (*−*5.5) because they recommend chemotherapy to very few patients; the EndoPredict and TCGA BRCA Subgroups sets recommended chemotherapy to no patients in seven and six of the seven splits, respectively. These results indicate that clinical context is necessary for the estimator to make productive use of gene expression, and that the gain is not specific to any single split (Figure 3).

**Figure 3:**
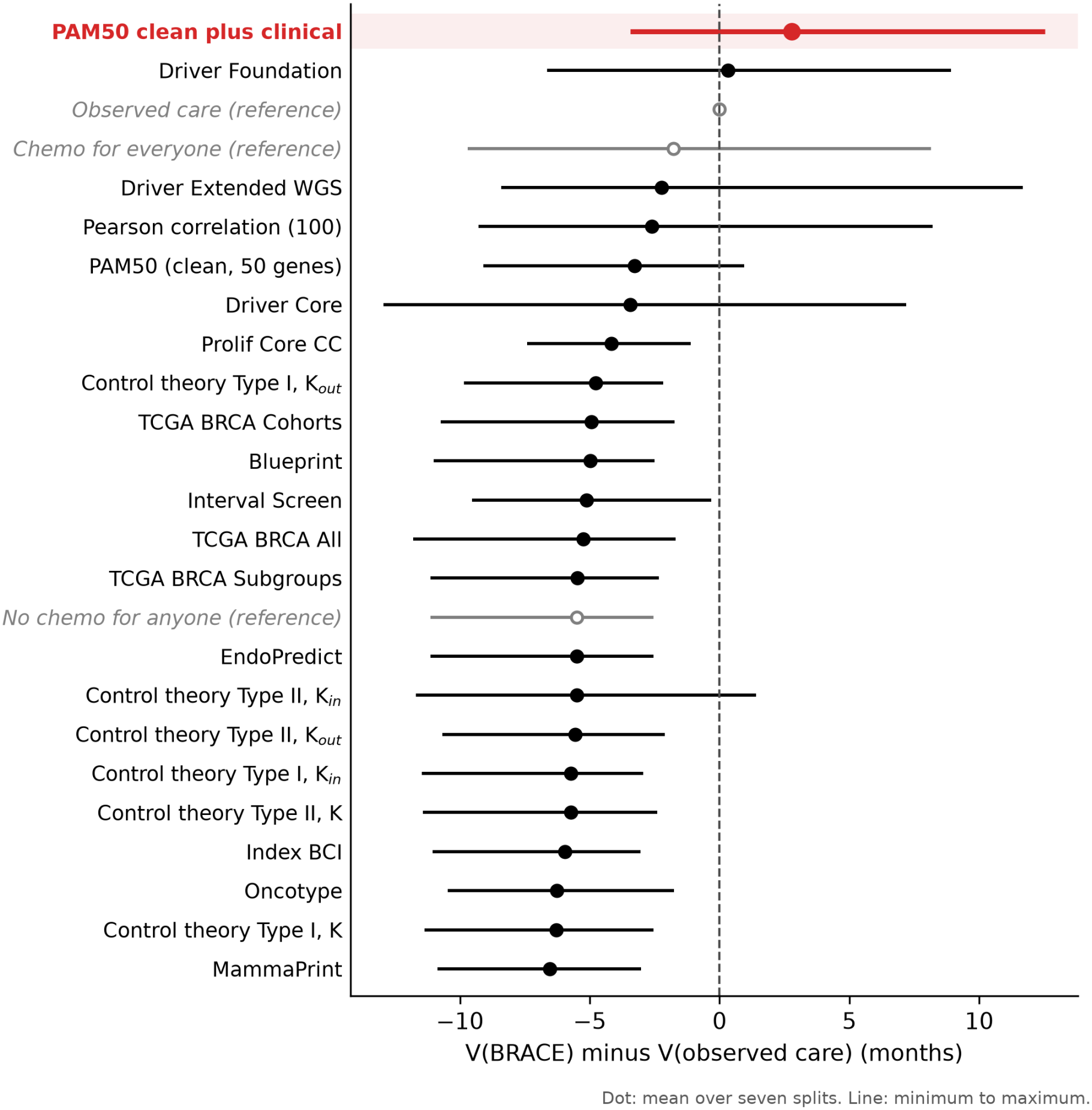
Policy value of each input relative to observed care across seven METABRIC training and test splits. Dots are the mean over splits of the doubly robust restricted survival value of the recommended policy minus that of observed care, in months of RMST at 150, on each split’s overlap population; lines span the minimum and maximum over splits. The three reference policies are shown in grey. PAM50 with clinical variables, the BRACE configuration, is highlighted.

The ranking also illustrates why the policy value, rather than alignment, is the appropriate criterion. For the pooled Followed versus Not Followed RMST difference, the policy that recommends no chemotherapy to any patient scores 18.7 months (range 13.8 to 24.4 across splits), matching the best input; this occurs because untreated patients had a better prognosis in this cohort, not because the policy benefits any patient. The policy value places that policy 5.5 months below observed care. Supplementary Tables S2, S4, and S5 show pooled alignment values for every input and split as descriptive material.

### 4.5. Stability of recommendations across refits

Refitting the estimator on seven training subsamples with the test set fixed, all seven estimates agreed in sign for 378 of 594 patients (63.6%): 346 confident no chemotherapy and 32 confident chemotherapy recommendations, every one identical to the recommendation of the full fit. The remaining 216 patients are flagged for abstention; they include 73 of the 105 patients recommended chemotherapy by the full fit, indicating that uncertainty is concentrated where the recommendation departs from the majority treatment. The median per-patient range of the estimated effect across refits was 20.9 months. Within the confident subset, the policy value of BRACE on the overlap population (104 patients) was 115.6 months, 7.2 months above no chemotherapy for all (95% CI *−*1.5 to 14.6) and equal to observed care (*−*0.2; 95% CI *−*20.5 to 15.3; Table 3), and the pooled RMST difference between aligned and non aligned patients was 16.8 months (95% CI 4.0 to 29.5; *p* = 0.010). Abstention therefore makes the uncertainty of the minority recommendation explicit without weakening the recommendations that BRACE makes.

### 4.6. Sensitivity to the gene list and to the outcome encoding

Two sensitivity analyses on the primary split examine the components of the input. With the PAM50 genes alone, without clinical variables, the pooled RMST difference was 17.3 months (95% CI 7.6 to 26.9), and the difference in the no chemotherapy arm was 13.7 months (95% CI *−*1.8 to 29.3; *p* = 0.084). Its policy value was 0.9 months above observed care in this split and *−*3.3 months on average across splits (Table 5). Supplying CausalPFN with censoring-aware outcomes instead of truncated follow-up produced policies that recommended chemotherapy to far more patients (255 with the IPCW pseudo outcome and 279 with RMST pseudo observations, against 105). With pseudo observations, the policy value on the overlap population was 115.9 months, 3.5 months above observed care (95% CI *−*17.1 to 22.8) and 9.7 months above no chemotherapy (95% CI *−*13.5 to 26.9), the highest point estimate of any configuration. In contrast, the IPCW pseudo outcome, which sets a fifth of training outcomes to zero, gave 99.7 months. The alignment contrasts within arms were null under both encodings. The policy value was therefore stable where the alignment contrasts were not, providing another reason to prefer it.

### 4.7. Semi synthetic benchmark with known effects

The METABRIC analyses cannot show whether the estimator recovers the true individual effects, because counterfactual outcomes are not observed; the semi-synthetic benchmark addresses this question. Table 6 summarises the 360 benchmark replicates. Averaged over all settings, CausalPFN with the primary outcome identified the correct sign of the individual effect for 78% of test patients and lost 3.0 of the 10.6 months of RMST that the optimal policy gains over the better constant policy. In comparison, the causal survival forest reached 71% and lost 4.6 months, and CausalPFN with the IPCW outcome reached 74% and lost 3.9 months. CausalPFN had the lowest regret in 26 of the 36 settings (the forest in 9, the IPCW variant in 1), and its recommended policy outperformed the better of the two constant policies in 96% of replicates against 82% for the forest. The advantage was largest in the most difficult settings: with 10% treated, CausalPFN retained 70% sign agreement and 4.9 months of regret against 59% and 7.9 months for the forest, and with 200 noise features 76% against 67%. All three estimators declined as the treated share fell and censoring increased. In the setting closest to METABRIC (10% treated, 60% censored), sign agreement was 57% to 61% for all three.

**Table 6:**
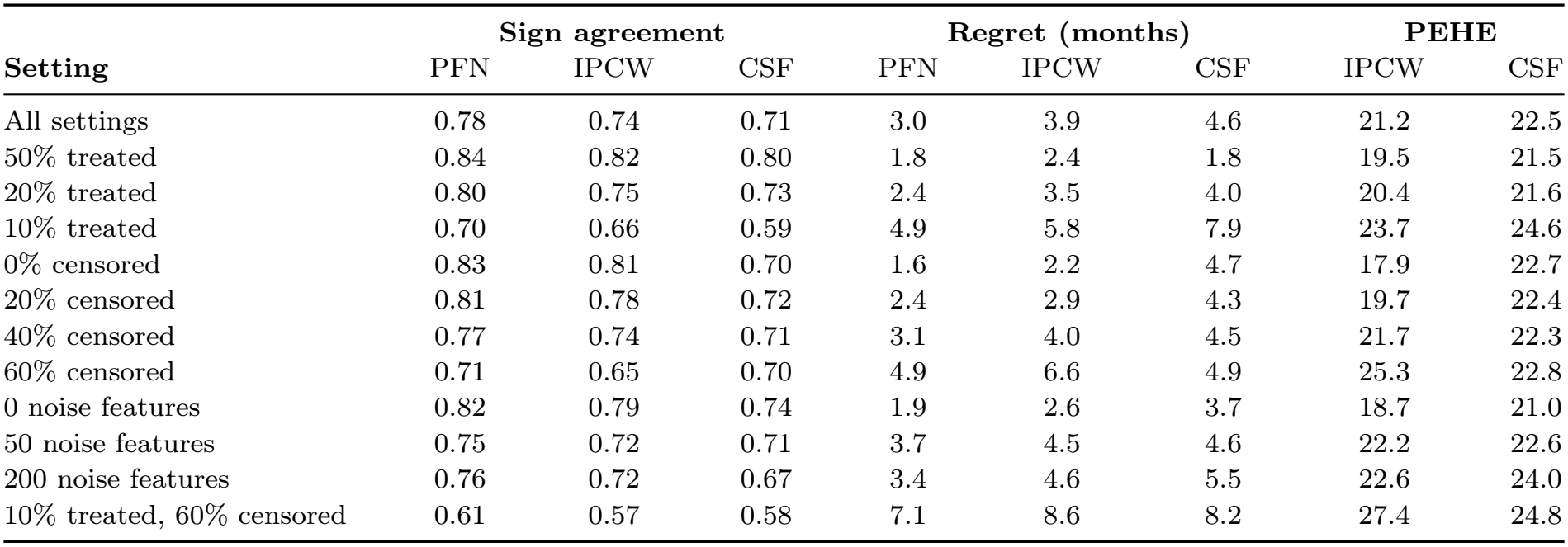
Semi-synthetic benchmark on METABRIC covariates with simulated treatment and survival (36 settings, 10 replicates each). Sign agreement is the share of test patients whose estimated effect has the sign of the true effect on RMST at 150 months; regret is the true value of the optimal policy minus the true value of the recommended policy, in months (the optimal policy gains 10.6 months over the better constant policy); PEHE is the root mean squared error of the estimated effect. Rows other than the first and last average over the remaining factors. PFN: CausalPFN with the primary outcome; IPCW: CausalPFN with the IPCW pseudo outcome; CSF: causal survival forest. PEHE is not shown for PFN because its outcome targets a different horizon.

### 4.8. CausalPFN and the causal survival forest on METABRIC

We compared BRACE, which uses CausalPFN, against three benchmarks: a random baseline, which assigns recommendations at random; a causal tree, which partitions the covariate space into subgroups with similar treatment effects (Athey & Imbens, 2016); and a causal survival forest, which aggregates many honest causal trees and accommodates right-censored survival outcomes (Cui et al., 2023). Without a predefined biological representation, BRACE and the pipeline in which the causal survival forest replaces CausalPFN produced similar performance, but CausalPFN gave the highest RMST difference (17.54 versus 17.12 months) and the strongest log-rank separation at the 150-month horizon (*p* = 0.0076). The comparison is summarized in Supplementary Table S3. The margin between the two estimators is small on this descriptive metric; the benchmark of Section 4.7 provides the quantitative comparison, and the practical advantage of CausalPFN is that it requires no retraining.

### 4.9. Cross-cohort recommendation coverage and stratified results

Cross-cohort transfer was assessed with the gene-only PAM50 configuration; a transfer analysis with the clinical representation is left for future work. When we used the METABRIC context for GSE20685, the PAM50 configuration recommended chemotherapy for 18/327 patients: 15 of 268 treated and 3 of 59 untreated. Thus, 256 patients disagreed with recorded treatment (253 treated patients recommended no chemotherapy and 3 untreated patients recommended chemotherapy). Under this shift, most alternative inputs recommended the same treatment to every patient; PAM50 was the only input that avoided this behaviour. This collapse is the pattern expected when overlap fails: with 82% of GSE20685 patients treated, the estimated propensity of chemotherapy is close to one for most patients, leaving little support for the no chemotherapy counterfactual.

The forward pooled RMST difference was 11.35 months (95% CI 0.64 to 22.05; RMST test *p* = 0.038). Within treated patients, the difference was 7.51 months (95% CI *−*14.32 to 29.33; *p* = 0.50). Only three untreated patients were recommended chemotherapy, making the untreated-arm comparison too sparse for reliable interpretation.

In the reverse direction, the GSE20685 context generated chemotherapy recommendations for 22/1,980 METABRIC patients: 4 treated and 18 untreated. Among untreated patients, the RMST difference was 7.99 months (95% CI *−*16.12 to 32.11; *p* = 0.52); among treated patients, it was *−*31.81 months (95% CI *−*81.79 to 18.17; *p* = 0.21). The treated aligned group contains only four patients, so this estimate is unstable; the pooled reverse comparison is driven by the majority class split and is therefore not reported.

### 4.10. Exploratory subtype analyses

The Luminal A subgroup comprised 700 patients (56 treated, 644 untreated) and had a 150-month RMST alignment difference of 13.23 months (*p* = 0.07). The HER2 subgroup comprised 224 patients (88 treated, 136 untreated), with a 13.38-month difference (*p* = 0.3) in the reported alternative input experiment. These exploratory analyses are consistent with known subtype differences in chemotherapy benefit; the full follow-up Luminal A result is given in Supplementary Figure S3.

## 5. Discussion

The results of this study show that a compact, clinically deployable gene panel becomes useful for treatment effect estimation when it is combined with the clinical variables that determine treatment. In METABRIC, the PAM50 plus clinical configuration produced chemotherapy recommendations whose estimated value equaled clinicians’ decisions and exceeded the value of withholding chemotherapy in every split, and it was the only one of 22 inputs to do so. Among untreated patients, those BRACE would have treated had a markedly shorter restricted survival than those it would have left untreated, consistently across splits. On data with known effects, CausalPFN recovered the direction of the individual effect for approximately four patients in five and lost less of the achievable benefit than the causal survival forest in most settings, while requiring no training. Taken together, these results support the central premise of BRACE, namely that a pretrained causal estimator, a small biological panel and routine clinical context are sufficient to produce recommendations that are at least as good as observed practice.

The contrast between gene-only and gene-plus-clinical inputs can be explained by the treatment assignment mechanism. Chemotherapy in METABRIC was assigned almost deterministically based on age, nodal status, grade, and receptor status. An estimator that uses only expression cannot distinguish the effect of chemotherapy from the prognosis of the patients who received it, so gene-only policies either reproduce the majority treatment or fall below observed care, and several collapse to recommending no chemotherapy for anyone. Including the clinical variables lets the estimator condition on the assignment mechanism, which is the identification condition in Section 3.2. The same observation determines how to evaluate recommenders in such cohorts: within the population where both treatments were realistically available, against observed care and the two constant policies, and with intervals from repeated splits. Under these conditions, a policy that matches observed care is a strong result, because observed care reflects the judgement of oncologists who had access to information that the model does not have.

A methodological finding of this work is that conventional alignment metrics can be matched by a trivial policy. The pooled difference in survival between patients whose care agreed or disagreed with a recommendation is largest for the policy that recommends the majority treatment to everyone, because agreement then coincides with the better prognosis group. In addition, the alignment contrasts were sensitive to the outcome encoding supplied to the estimator, whereas the policy value was not (Section 4.6). Reporting reference policies and overlap diagnostics is inexpensive and should be standard for any treatment recommender assessed on observational data.

The stability analysis adds a practical safeguard. Two thirds of patients receive a recommendation that all refits agree on, and these recommendations retain the benefit of the full policy. Uncertainty is concentrated among patients for whom the recommendation differs from the majority pattern, and for whom a clinician is most likely to seek additional input rather than a definitive recommendation. We consider this kind of abstaining recommender a realistic form for a decision support tool.

### Limitations

The evidence is retrospective and observational. No counterfactual outcomes are available, so the policy value depends on correctly specifying the propensity and outcome models, and its confidence intervals include zero for every comparison with observed care. Treatment overlap in METABRIC confines identifiable conclusions to 173 of the 594 test patients. The survival contrasts within observed arms are descriptive and, in the treated arm, compatible with both benefit and harm; the untreated arm comparison rests on 59 patients.

CausalPFN models a scalar outcome, so censoring enters the primary analysis through truncated follow-up and is corrected only at evaluation. Moreover, the censoring-aware encodings changed the recommendations substantially even though the policy value was stable. The semi-synthetic benchmark simulates independent censoring and a smooth effect, and in the setting closest to METABRIC all estimators were weak, so it supports the estimator but does not prove that the real effects were recovered.

The binary chemotherapy indicator ignores regimen, dose and timing, and chemotherapy initiation relative to time zero is not recorded, so immortal time bias cannot be excluded. The input comparison spans 22 inputs without multiplicity correction, and names of commercial panels denote published gene lists, not the assays. The cross-cohort analysis used the gene-only configuration.

BRACE is a research method, not a clinical decision tool. Clinical use would require a defined target population and decision time, prospective validation of measurement and preprocessing, clinician review of abstentions, and assessment of benefits and harms. The present results do not justify recommending or withholding chemotherapy for an individual patient; they justify testing the approach in cohorts with greater treatment overlap, such as trial populations.

## 6. Conclusion

In this study, we developed BRACE, a framework that combines a compact biological representation, clinical context and a causal foundation model that requires no retraining to recommend chemotherapy for breast cancer patients. We also introduced an evaluation protocol for assessing such recommenders on observational cohorts. In METABRIC, PAM50 expression with routine clinical variables was the only one of 22 inputs whose recommended policy was estimated to be at least as valuable as observed care and more valuable than withholding chemotherapy in every split, and untreated patients whose care agreed with BRACE had a restricted mean survival 17.9 months longer than those it would have treated. On data with known effects, CausalPFN recovered the direction of individual benefit for 78% of patients and had the lowest regret in 26 of 36 settings. By exposing the trivial policies that alignment metrics reward, making recommendation uncertainty explicit through abstention, and validating the estimator on known effects, BRACE provides both a practical direction for personalized chemotherapy recommendation and a template for rigorous evaluation.

## CRediT authorship contribution statement

**Deanna Elizabeth Parkinson:** Methodology, Software, Investigation, Formal analysis, Writing – original draft. **Thuc Duy Le:** Conceptualization, Supervision, Writing – review & editing. **Sindy Licette Pinero:** Conceptualization, Methodology, Formal analysis, Validation, Visualization, Supervision, Project administration, Writing – review & editing.

## Ethics statement

This study used publicly available retrospective datasets. No new data from human participants were collected.

## Acknowledgments

This research did not receive any specific grant from funding agencies in the public, commercial, or not-for-profit sectors.

## Data availability

The METABRIC dataset is available through cBioPortal and the GSE20685 dataset through the Gene Expression Omnibus. The BRACE code, environment specification, model checkpoint hash, run scripts, and summary outputs behind each table and figure are available at https://github.com/dea-debugs/BRACE.

## Declaration of generative AI and AI assisted technologies in the writing process

During the preparation of this work the authors used Claude (Anthropic) to improve the readability and language of the manuscript. After using this tool, the authors reviewed and edited the content as needed and take full responsibility for the content of the publication.

