## Supplementary Material for "BRACE: Biologically grounded Recommendation And Causal Estimation for personalised breast cancer chemotherapy"

### BRACE: **B**iologically grounded **R**ecommendation **A**nd **C**ausal **E**stimation for personalised breast cancer chemotherapy


Deanna Elizabeth Parkinson[a], Thuc Duy Le[b], Sindy Licette Pinero[b,*]

[a] *School of Mathematical Sciences, Adelaide University, Ingkarni Wardli, Adelaide SA 5000, Australia*
[b] *School of Computer Science and Information Technology, Adelaide University, Mawson Lakes Blvd, Adelaide, South Australia 5095, Australia*


#### 1. Benchmark settings

Table S1 reports the implementation and hyperparameter settings for CausalPFN and the three benchmark estimators. The random baseline performs no model fitting and ignores all covariate information by design. CausalPFN used capped observed follow-up without censoring correction; the forest used event status during fitting. For the METABRIC analysis, both use a numerical horizon of 360 months, but this does not establish equivalent causal targets. The causal survival forest extends generalized random forests to right-censored survival outcomes (Cui et al., 2023), aggregating honest causal trees and estimating conditional treatment effects through adaptive weighting of neighbouring observations

Table S1: Implementation settings for CausalPFN and the benchmark estimators. CausalPFN was run in Python; the causal survival forest and causal tree were run in R. All runs used a fixed random seed for reproducibility.

| Estimator | Software | Settings |
| --- | --- | --- |
| CausalPFN | Python 3.12.15 (arm64)<br>`causalpfn` v0.1.4, `torch` 2.14.1<br>checkpoint `causalpfn_v0.pt`<br>SHA256 4f0f5371…7841d | `CATEEstimator` class, default hyperparameters<br>Fixed seed (123) for Python, NumPy and PyTorch<br>Clinical covariates: training median imputation with missingness indicators<br>Outcome: capped observed follow-up, 360 months<br>Trained on full training cohort, applied to test set |
| Causal survival forest | R<br>`grf` v2.6.1 | METABRIC: 6000 trees, subsampling fraction 0.4, minimum node size 30, horizon 360 months<br>Semi synthetic benchmark: 2000 trees, horizon 150 months<br>Honest splitting and all other hyperparameters at defaults |
| Causal tree | R<br>`causalTree`<br>(commit 51a8762) | Split rule `CT`, `split.Honest = TRUE`<br>Cross-validation `xval = 5`<br>Minimum leaf size `minsize = 30`<br>`split.Bucket = FALSE`, all others at defaults |
| Random baseline | — | Random permutation of treatment labels<br>Fixed seed for reproducibility<br>No model fitting, covariates ignored by design |


[*] Corresponding author.
*Email addresses:* `deanna.parkinson@student.adelaide.edu.au` (Deanna Elizabeth Parkinson), `thuc.le@adelaide.edu.au` (Thuc Duy Le), `sindy.pinero@adelaide.edu.au` (Sindy Licette Pinero)

while accounting for censoring. The causal tree applies recursive partitioning to estimate heterogeneous treatment effects (Athey & Imbens, 2016), assigning each test patient to a terminal node and using the corresponding leaf-level estimate.

#### 2. Random seed stability

To assess stability across data splits, every input was run with seven random seeds (123, 26, 314, 11, 24, 150 and 111), each yielding a different training and testing partition of the same size (1,386 training and 594 testing patients). Table S2 reports, for each input and seed, the pooled RMST difference at the 150-month horizon (Followed minus Not Followed) and the number of test patients recommended chemotherapy. The last row is the trivial policy that recommends no chemotherapy to anyone; its pooled value equals the RMST difference between untreated and treated patients in that split and ties or exceeds the best input in every seed, which is why the main text ranks inputs by policy value rather than by this metric. Inputs that recommend chemotherapy to nobody (count 0) coincide with that policy. The seed 150 test set contains 122 treated and 472 untreated patients; the other splits contain 136/458 (123), 118/476 (26), 132/462 (314), 116/478 (11), 126/468 (24) and 130/464 (111).

Table S2: Pooled RMST difference at 150 months (Followed minus Not Followed, in months) for every biological input and seed, with the number of test patients recommended chemotherapy in brackets. PAM50 uses the complete 50 gene list. The reference row is the policy that recommends no chemotherapy to every patient.

| Input | Feat. | Seed 123 | Seed 26 | Seed 314 | Seed 11 | Seed 24 | Seed 150 | Seed 111 |
|---|---|---|---|---|---|---|---|---|
| PAM50 + clinical (BRACE) | 65 | 13.58 (105) | 21.61 (77) | 17.72 (144) | 15.06 (67) | 27.57 (73) | 17.89 (155) | 17.93 (109) |
| PAM50 alone | 50 | 17.27 (69) | 16.51 (49) | 13.10 (19) | 14.63 (35) | 23.13 (60) | 17.94 (70) | 16.66 (50) |
| Pearson correlation | 100 | 16.74 (44) | 18.29 (85) | 9.67 (31) | 15.40 (38) | 14.53 (78) | 14.28 (121) | 17.56 (52) |
| Driver Core | 40 | 17.92 (50) | 17.70 (37) | 12.93 (45) | 14.43 (27) | 20.32 (62) | 14.62 (101) | 18.26 (40) |
| Driver Extended WGS | 92 | 13.51 (36) | 19.20 (29) | 17.41 (15) | 15.42 (7) | 24.74 (35) | 18.52 (65) | 22.95 (23) |
| Driver Foundation | 38 | 15.43 (70) | 15.39 (49) | 14.61 (35) | 17.05 (25) | 17.51 (51) | 16.56 (86) | 18.98 (27) |
| TCGA BRCA Cohorts | 32 | 12.79 (75) | 13.89 (54) | 11.85 (51) | 15.84 (56) | 22.87 (65) | 13.35 (108) | 15.33 (55) |
| TCGA BRCA Subgroups | 17 | 17.12 (0) | 20.36 (0) | 13.63 (0) | 14.57 (0) | 22.34 (0) | 24.71 (0) | 17.83 (2) |
| TCGA BRCA All | 49 | 15.92 (60) | 18.62 (35) | 13.72 (36) | 19.17 (30) | 19.20 (45) | 15.42 (91) | 17.16 (49) |
| Interval Screen | 45 | 17.23 (53) | 16.30 (30) | 12.93 (26) | 17.56 (10) | 21.53 (42) | 13.63 (100) | 20.02 (19) |
| Prolif Core CC | 42 | 14.52 (13) | 19.58 (6) | 11.41 (9) | 14.70 (7) | 26.65 (23) | 17.94 (74) | 20.04 (12) |
| MammaPrint-derived | 23 | 16.89 (35) | 19.08 (8) | 12.96 (4) | 13.20 (10) | 22.18 (25) | 25.08 (33) | 19.03 (23) |
| Blueprint-derived | 74 | 17.91 (11) | 20.42 (1) | 13.63 (0) | 14.57 (0) | 21.75 (4) | 26.86 (10) | 17.31 (1) |
| Oncotype-derived | 11 | 8.96 (66) | 19.31 (6) | 13.28 (1) | 14.57 (0) | 23.48 (48) | 19.53 (61) | 17.04 (24) |
| EndoPredict-derived | 8 | 17.12 (0) | 20.36 (0) | 13.63 (0) | 14.57 (0) | 22.34 (0) | 24.71 (0) | 17.93 (0) |
| BCI-derived | 10 | 16.47 (1) | 20.36 (0) | 13.66 (1) | 16.87 (4) | 22.39 (8) | 22.54 (34) | 16.44 (5) |
| CT Type I, $K$ | 100 | 17.12 (0) | 15.41 (27) | 12.92 (1) | 12.96 (8) | 19.98 (26) | 21.27 (34) | 17.23 (5) |
| CT Type I, $K_{in}$ | 100 | 18.77 (9) | 19.58 (5) | 13.37 (2) | 15.98 (3) | 26.07 (24) | 21.37 (31) | 16.66 (5) |
| CT Type I, $K_{out}$ | 100 | 16.55 (21) | 19.63 (23) | 13.44 (4) | 14.26 (7) | 22.09 (22) | 22.57 (32) | 17.46 (8) |
| CT Type II, $K$ | 100 | 16.25 (3) | 19.83 (1) | 13.04 (1) | 14.02 (4) | 21.33 (13) | 21.04 (36) | 17.11 (7) |
| CT Type II, $K_{in}$ | 100 | 16.73 (16) | 23.43 (13) | 14.53 (3) | 11.97 (10) | 22.76 (9) | 15.09 (66) | 20.55 (10) |
| CT Type II, $K_{out}$ | 99 | 17.67 (15) | 20.50 (27) | 10.76 (19) | 12.79 (27) | 19.35 (36) | 17.88 (64) | 19.39 (22) |
| *Ref.: no chemotherapy for all* | | 17.12 (0) | 20.36 (0) | 13.63 (0) | 14.57 (0) | 22.34 (0) | 24.71 (0) | 17.93 (0) |

#### 3. Threshold sensitivity

Table S7 re-evaluates the saved PAM50–CausalPFN test scores at four thresholds, including a positive threshold. This is post hoc sensitivity analysis without refitting; it must not be used to select a threshold on the final test outcomes. Raising the cutoff reduces recommendation coverage and makes within-arm estimates unstable. None of these thresholds establishes a treatment-benefit signal in the chemotherapy arm.

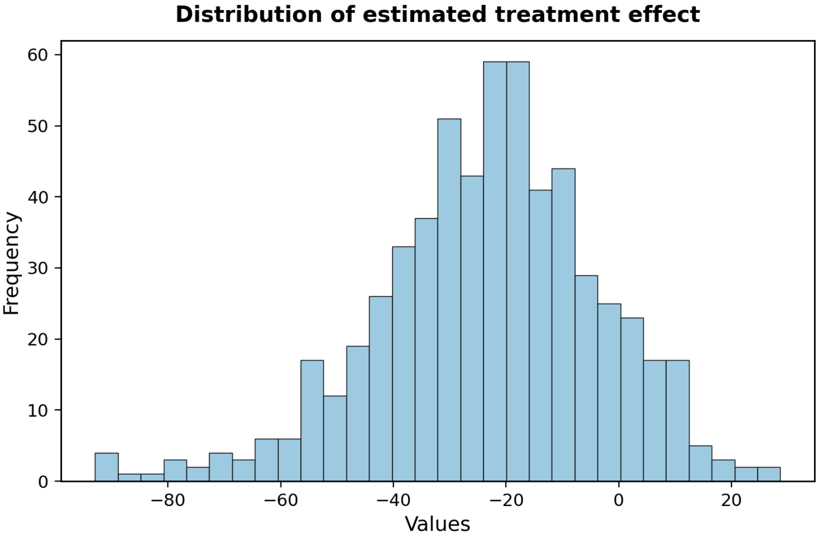


Figure S1: Distribution of the estimated chemotherapy treatment effect $\hat{\tau}_i$ for the primary METABRIC model (test set, $n = 594$). The dashed line marks the zero recommendation threshold defined in the main text; 88.2% of patients have a negative estimated effect and are therefore recommended no chemotherapy.

#### 4. Additional benchmark results

Table S3: BRACE performance across benchmarks in METABRIC without a predefined biological representation. RMST difference is reported as Followed minus Not Followed at the horizon of 150 months. CSF: Causal Survival Forest. The causal tree was not evaluated without a predefined biological representation because fitting recursive partitioning directly on several thousand transcriptomic features was computationally infeasible; results for the causal tree with biological inputs are reported in Supplementary Table S5.

| **Metric** | **Random** | **Causal tree** | **CSF** | **CausalPFN** |
| --- | --- | --- | --- | --- |
| Log-rank $p$, full follow-up | 0.114 | N/A | 0.294 | 0.185 |
| Log-rank $p$, 150 months | 0.313 | N/A | 0.010 | 0.008 |
| Log-rank $p$, 175 months | 0.207 | N/A | 0.053 | 0.037 |
| RMST difference, months | 6.280 | N/A | 17.120 | 17.540 |

This section collects the secondary analyses referenced in the Results: the combination of PAM50 with control-theory gene sets (Table S4, Figure S2), the ranking of biological inputs under a causal-tree estimator (Table S5), and the exploratory Luminal A subgroup (Figure S3).

Table S4: Performance of combined feature selection used with CausalPFN. All variants combine the listed control theory ranking with PAM50. RMST differences are reported as Followed minus Not Followed (months).

| **Ranking** | **Total no. features** | **RMST difference** |
|:---|---:|---:|
| | *Type I* | |
| $K$ | 148 | 16.60 |
| $K$ | 100 | 13.89 |
| $K_{in}$ | 148 | 17.26 |
| $K_{in}$ | 100 | 14.02 |
| $K_{out}$ | 148 | 12.43 |
| $K_{out}$ | 100 | 15.92 |
| | *Type II* | |
| $K$ | 146 | 14.80 |
| $K$ | 100 | 15.67 |
| $K_{in}$ | 146 | 16.45 |
| $K_{in}$ | 100 | 13.99 |
| $K_{out}$ | 147 | 13.76 |
| $K_{out}$ | 100 | 12.91 |

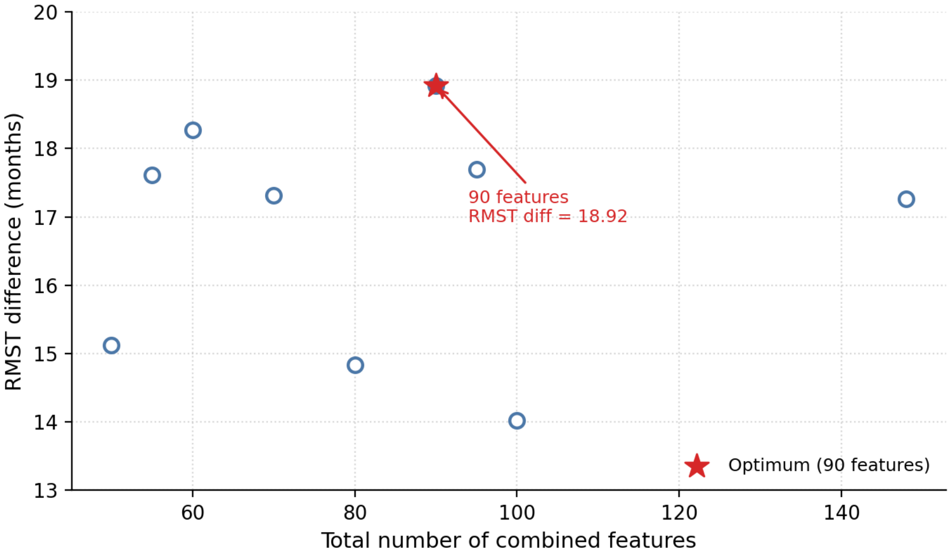


Figure S2: Effect of varying the number of combined features on survival separation. All configurations combined Type I, $K_{in}$ control theory genes with the PAM50 gene set, using CausalPFN, and all reached significance ($p < 0.05$). RMST differences are reported as Followed minus Not Followed (months). The largest reported value in this sweep is 18.92 months at 90 features; this exploratory maximum is not a validated optimum.

Table S5: Ranking of biological inputs under a causal tree estimator. RMST differences are reported in months. These experiments required the high-performance computing system described in the Methods.

| **Method** | **$p$-value** | **RMST difference** |
|:---|---:|---:|
| Mutual information + Causal Tree | 0.24 | 5.35 |
| Pearson correlation + Causal Tree | 0.01 | 12.55 |
| Control theory Type I by $K_{out}$ + Causal Tree | 0.44 | 3.49 |
| PAM50 + Causal Tree | 0.01 | 13.87 |

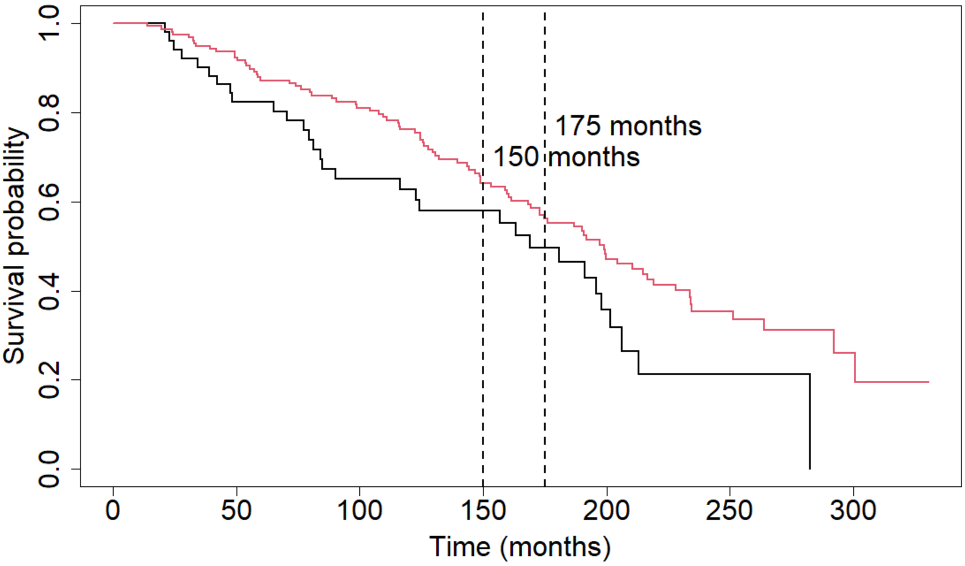


Figure S3: Exploratory Luminal A subtype analysis using BRACE, with the model trained and evaluated on METABRIC. Shown over full follow-up; this exploratory subgroup is presented for consistency with established subtype biology rather than as a confirmatory result, and the 150- and 175-month horizons are marked.

#### 5. Survival-curve horizon

Figure S4 shows the full follow up pooled alignment comparison for PAM50 alone. Its log-rank result is not significant ($p = 0.131$), compared with $p = 0.017$ at 175 months and $p = 0.002$ at 150 months. The result therefore depends on the horizon and should be read as exploratory.

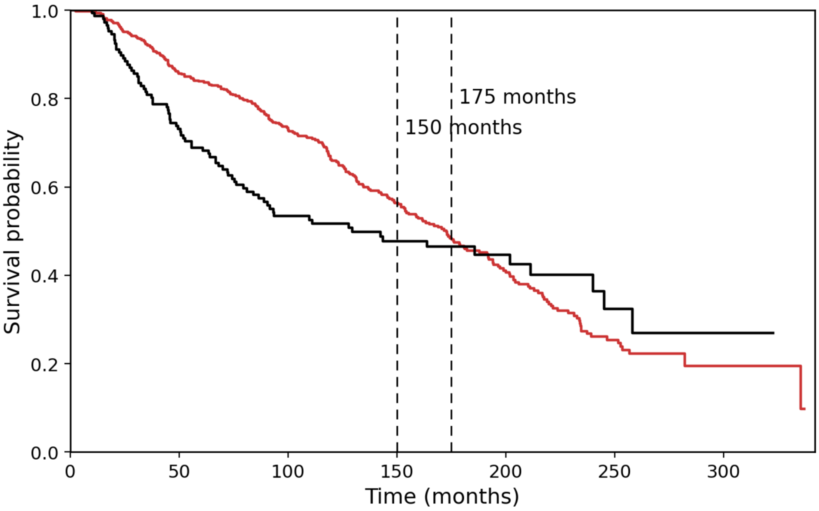


Figure S4: Full follow up survival comparison in METABRIC for BRACE with PAM50 alone, without clinical variables. The red curve denotes patients who followed the BRACE recommendation and the black curve those who did not; dashed lines mark the 150- and 175-month horizons. The 150-month window is used for the primary comparison.

#### 6. Gene-set descriptions

Table S6 lists the research gene subsets used in the benchmark, together with the publication from which each subset was derived. These subsets were curated for this study and are not implementations of the corresponding commercial assays.

Table S6: Biological inputs evaluated in the benchmark, with the number of genes used and a brief description or source.

| **Gene set** | **No. genes** | **Description / source** |
| --- | ---: | --- |
| PAM50 | 50 | Intrinsic subtype gene list (Parker et al., 2009). |
| Pearson correlation | 100 | Top genes ranked by the absolute correlation of expression with the survival outcome (filter feature selection) (Guyon & Elisseeff, 2003). |
| *Expert-curated panels* | | |
| Oncotype DX | 11 | Available research subset associated with the 21-gene recurrence-score assay (Paik et al., 2004). |
| MammaPrint | 23 | Subset of the 70-gene prognostic signature (van ’t Veer et al., 2002). |
| EndoPredict | 8 | Eight research expression features; no commercial scoring algorithm (Filipits et al., 2011). |
| Blueprint | 74 | Genes of the 80-gene molecular subtyping profile (Krijgsman et al., 2012). |
| Breast Cancer Index | 10 | Genes underlying the HOXB13/IL17BR and molecular-grade index (Zhang et al., 2013). |
| Driver Core | 40 | Study-curated driver set derived from Pereira et al. (2016). |
| Driver Extended WGS | 92 | Curated subset derived from Nik-Zainal et al. (2016). |
| Driver Foundation | 38 | Foundational driver-study subset derived from Stephens et al. (2012); not a commercial Foundation panel. |
| TCGA BRCA Cohorts | 32 | Study-curated subset derived from TCGA Network (2012). |
| TCGA BRCA Subgroups | 17 | Study-curated subgroup subset derived from TCGA Network (2012). |
| TCGA BRCA All | 49 | Study-curated combined subset derived from TCGA Network (2012). |
| Interval Screen | 45 | Interval versus screen-detected comparison derived from Mills et al. (2024). |
| Prolif Core CC | 42 | Study-curated proliferation module derived from Whitfield et al. (2006) and Russnes et al. (2017). |
| *Control theory (network controllability)* | | |
| Type I / Type II, ranked by $K$, $K_{in}$, $K_{out}$ | 100 each | Top genes from the directed human protein-interaction network ranked by controllability metrics ($K$: degree; $K_{in}/K_{out}$: in-/out-degree) (Vinayagam et al., 2016). |

#### 7. PAM50 threshold sensitivity from saved scores

Table S7: Post hoc threshold sensitivity for the saved PAM50–CausalPFN METABRIC test scores ($n = 594$). RMST differences are aligned minus non-aligned within each recorded treatment arm at 150 months. Confidence intervals use Kaplan–Meier integration with Greenwood variance and a normal approximation. All tests are exploratory and unadjusted.

| Cutoff | Chemo rec. | Untreated arm: difference (95% CI) | Treated arm: difference (95% CI) |
|---:|---:|:---|:---|
| −20 | 267 | 5.26 (−3.12, 13.65) | −3.88 (−22.64, 14.89) |
| −10 | 145 | 11.45 (0.22, 22.69) | 0.08 (−19.13, 19.30) |
| 0 | 70 | 19.19 (3.31, 35.08) | 6.24 (−16.11, 28.59) |
| 10 | 22 | −4.00 (−27.40, 19.40) | 0.03 (−34.82, 34.88) |

At cutoff 10, only 13 untreated and nine treated patients are recommended chemotherapy, so these comparisons are imprecise. At cutoff 20 only four patients are recommended chemotherapy (two in each arm); asymptotic intervals for that cutoff are not reported because of sparse support. Threshold choice requires independent validation and a clinical utility criterion, not maximisation of retrospective alignment significance.

#### 8. Descriptive audit of the METABRIC test set

Table S8: Recorded treatment and recommendation groups in the saved test export. Deaths are over all available follow-up. ER and node-positive counts use non-missing denominators. These are descriptive summaries, not causal comparisons.

| Recorded / recommended | $n$ | Deaths | Mean age | ER-positive | Node-positive |
|:---|---:|---:|---:|---:|---:|
| No chemo / no chemo | 418 | 240 | 63.7 | 375/411 | 159/399 |
| No chemo / chemo | 40 | 23 | 67.7 | 22/37 | 10/38 |
| Chemo / no chemo | 106 | 56 | 49.3 | 40/106 | 87/99 |
| Chemo / chemo | 30 | 14 | 51.5 | 10/29 | 23/29 |

The test set contains 333 deaths and 261 censored observations over available follow-up. Age has no missing values; ER has 11 missing values and nodal status has 29. Stage and grade are not explicit columns in this saved clinical export. The full METABRIC export contains 1,143 deaths and 837 censored observations, while the GSE20685 export contains 83 deaths and 244 censored observations. Clinical columns joined into the GSE20685 evaluation export are missing, so they cannot support adjusted external analysis without recovering the original cohort metadata.

#### 9. Policy value estimation

The restricted survival value of a policy $\pi$ is $V_h(\pi) = \mathbb{E}[\min\{S(\pi(X)), h\}]$, with $h = 150$ months. The BRACE policy, $\pi_{\mathrm{BRACE}}(x) = \mathbb{1}[\hat{\tau}(x) > 0]$, was compared with observed care and with the two constant policies (chemotherapy for all, no chemotherapy for all).

The propensity of chemotherapy $e(x) = \Pr(T = 1 \mid X = x)$ was fitted on the training partition by $\ell_2$ penalized logistic regression on the clinical variables available in METABRIC (age, number of positive lymph nodes, Nottingham Prognostic Index, ER, PR and HER2 status, grade, tumor size and stage, with missing value indicators) together with the PAM50 representation; the estimated propensities were clipped to $[0.02, 0.98]$. Right censoring was handled with inverse probability of censoring weights from Kaplan–Meier estimates of the censoring distribution by treatment arm. Outcome models $m_t(x) = \mathbb{E}[\min\{S, h\} \mid X = x, T = t]$ were ridge regressions on the censoring-weighted restricted times, fitted by arm on the training partition. We report the Hajek inverse probability weighted (IPW) estimator and the augmented doubly robust (DR) estimator (Robins et al., 1994; Dudík et al., 2011)

$$\hat{V}_h(\pi) = \frac{1}{n} \sum_{i=1}^{n} \Big\{ m_{\pi(X_i)}(X_i) + \frac{\mathbb{1}[T_i = \pi(X_i)]\, w_i^c}{e_{\pi(X_i)}(X_i)} \big( Y_i^h - m_{\pi(X_i)}(X_i) \big) \Big\}, \tag{1}$$

where $Y_i^h$ is the observed restricted time, $w_i^c$ the censoring weight, and $e_1 = e$, $e_0 = 1 - e$.

Overlap was assessed by arm using the share of patients with $e(x) \notin [0.05, 0.95]$, the standardized mean differences before and after weighting, and the effective sample size of the weights. Policy values were estimated on the full test set and on the overlap population $0.1 \leq e(x) \leq 0.9$. Percentile bootstrap confidence intervals used 500 resamples of both partitions, with the nuisance models refitted in each resample. Sensitivity analyses used clinical variables alone, PAM50 alone, and nuisance models cross-fitted on the test set.
